# Predicting Complex Hospital Admissions: A Comparative Analysis of Machine Learning Models Using ICD-10-CM versus ICD-10-CM Plus SNOMED CT

**DOI:** 10.64898/2026.12.09.26370055

**Authors:** David Sánchez Barcenilla, Santiago Frid, Xavier Pastor Durán, Petter Axcell Peñafiel Macías, Clara Brunet Villarejo, Elisa Asensio Blasco, Narcís Macià, Ricardo Garrido Bejar, Artur Conesa González, Xavier Borrat

**Author notes:** Corresponding author: David Sánchez Barcenilla.

## Abstract

**Background:** ICD-10-CM is widely used for predicting hospital outcomes but lacks granularity to capture early clinical manifestations. SNOMED CT offers a richer representation of patient history through detailed encoding of health problems from signs and symptoms to diagnostics.

**Objective:** To assess whether incorporating SNOMED CT medical history improves the prediction of complex hospital admissions compared to ICD-10-CM-based models alone.

**Methods:** A retrospective study was conducted on 4,369 adult hospital episodes from Hospital Clínic de Barcelona. Complexity was defined as hospital stay ≥7 days, ICU admission or in-hospital mortality. Four supervised machine learning models (Random Forest, Logistic Regression, XGBoost, LinearSVC) were trained using pre-admission data with and without SNOMED CT variables. Performance was evaluated using AUC and F1-score with statistical comparison via the DeLong test.

**Results:** Including SNOMED CT consistently improved model performance across all algorithms with modest but statistically significant increases in AUC (e.g., Random Forest: 0.8503 vs. 0.8666; Logistic Regression: 0.8353 vs. 0.8554; p < 0.05). The XGBoost model with SNOMED CT achieved the best performance (F1-score: 0.7428).

**Conclusions:** SNOMED CT provides complementary predictive information beyond ICD-10-CM, enhancing model performance. However, its potential is limited by non-systematic recording, highlighting the need for standardized documentation to maximize its clinical utility.

## 1. Introduction

### 1.1. Background and Motivation

Modern healthcare systems generate vast amounts of structured data, the secondary use of which is vital for improving clinical decision-making. While traditional classifications like the International Classification of Diseases, Tenth Revision, Clinical Modification (ICD-10-CM), are based on diagnoses and are the standard for predicting clinical complexity [4, 7] and hospital costs [8], the Systematized Nomenclature of Medicine – Clinical Terms (SNOMED CT) offers a more granular semantic representation [1]. SNOMED CT allows for a more precise characterization of the patient by capturing signs and symptoms in addition to established diagnoses [1, 3], as ICD-10-CM does exclusively.

### 1.2. Objectives and Scope

The primary objective of this study is to evaluate predictive models for hospital admission complexity (here defined by hospital stay lasting 7 or more days [2], ICU admission or patient’s in-hospital death) to determine if incorporating health problems from medical history encoded in SNOMED CT improves performance over models using only diagnoses from medical history encoded in ICD-10-CM. The study analyzes 4,369 adult hospital episodes recorded between November 2024 and December 2025 at the Hospital Clínic de Barcelona.

#### Hypothesis

The inclusion of SNOMED CT-coded health problems from the patient’s medical history in addition to basic pre-admission information (age, sex and ICD-10-CM-coded medical history) provides better clinical characterization and improves the predictive performance of supervised learning models for identifying complex hospital admissions at the time of admission compared with models based solely on age, sex and ICD-10-CM-coded medical history.

### 1.3 State of the Art

The development of predictive models is essential for optimizing resource management. Research by Roberts et al. [1] demonstrated that high-specificity SNOMED CT concepts explain a greater variance in predicting Length of Stay (LoS) for pneumonia patients than traditional clinical predictors like the Charlson Comorbidity Index.

Supervised learning has shown significant results in this field. Lee et al. [2] utilized the OMOP Common Data Model and XGBoost to achieve an AUROC of 0.891 in predicting LoS for planned admissions. Chen et al. [5] utilized heterogeneous data from MIMIC-IV, concluding that multimodal integration via neural networks improves LoS prediction. Bacchi et al. [6] reviewed various models (SVM, Random Forest, etc.), noting that while promising, more standardized and transparent methodologies are required to validate their results. Chen [3] investigated the relationship between SNOMED CT problems at the start of hospitalization and ICD-10 discharge diagnoses at Hospital Clínic de Barcelona, reaching an accuracy of 69.8% with Decision Trees. Chrusciel et al. [4] compared unstructured free text versus structured ICD-10 data to predict LoS, finding similar accuracies of approximately 75%. Monterde et al. [7] and Folguera et al. [8] validated the Queralt Indices (based on ICD-10 diagnoses and procedures) for predicting with Logistic Regression in-hospital events and costs, respectively, although their work included data from the episode itself rather than just pre-admission history.

However, the clinical utility of these supervised learning approaches heavily relies on the availability of structured and standardized electronic health records. As Asensio et al. [9] explain, our institution, the Hospital Clínic de Barcelona, historically recorded health problems in a highly irregular and inconsistent manner, relying primarily on non-standardized free-text entries that were neither computable nor retrievable, but since April 2024 we implemented a new workflow based on a structured list of health problems coded in SNOMED CT and assisted by a Natural Language Processing (NLP) tool from the moment of patient admission; this transition achieved a significant improvement in data quality and availability.

## 2. Materials and Methods

### 2.1. Materials

The study was conducted using a Python-based virtual environment with the following primary libraries: matplotlib 3.10.8, numpy 2.4.4, pandas 3.0.2, scikit-learn 1.8.0, xgboost 3.2.0, openpyxl 3.1.5, seaborn 0.13.2, statsmodels 0.14.6, confidenceinterval 1.0.5 and shap 0.51.0. An additional *ad hoc* environment was created for statistical comparison using rocauc-comparison 0.1.1 with numpy 1.26.4, scipy 1.11.4, pandas 2.1.4 and scikit-learn 1.3.2.

### 2.2. Methodology and Data Processing

This is a retrospective, observational study using a machine learning approach for predictive analysis. Data were sourced from SAP, the health information system of Hospital Clínic de Barcelona, and Datanex, the pseudonymized institutional data warehouse of the same institution.

The processing pipeline included:

1. Cohort construction: The cohort construction process started from all adult hospital admission episodes with clinical information available in both the Health Problems List coded in SNOMED CT (202111 Version) from SAP (with data between November 2024 and December 2025) and Datanex (from which age, sex and present-on-admission ICD-10-CM codes were captured), resulting in 15,355 eligible episodes (where a patient may have more than one episode). Next, only episodes with health problems that were active before the start of the hospital admission were retained, reducing the cohort to 8,011 episodes. Finally, to ensure sufficient representation, only health problems being recorded at least 10 times were considered, yielding a final study cohort of 4,369 hospital admission episodes with complete clinical information. No nulls were accepted so that all episodes have age at start, sex, at least one ICD-10-CM diagnostic, at least one SNOMED CT health problem and admission complexity.
2. Pseudonymization: Double pseudonymization of patient and episode IDs (the first pseudonymization is the one accomplished by Datanex and the second pseudonymization is applied by us in order to reduce the reidentification risk) and simple pseudonymization (just one time) of SNOMED CT codes, ICD-10-CM codes and staff IDs (these last three concepts are replaced by random numbers and the main SNOMED CT and ICD-10-CM codes used by the selected model are reidentified later to develop the discussion).
3. Time-shifting of dates: all dates were shifted to a new date between 400 days before the original date or 500 days later the original date consistently within the episode.
4. Binary Formatting: ICD-10-CM and SNOMED CT data were converted to binary format so the final dataset had just one row per episode.
5. Variable Selection: Features included age, sex, pre-admission medical history and the target variable (complex_admission, binary). The final cohort included 1,318 distinct ICD-10-CM diagnoses and 201 distinct SNOMED CT health problems. To reduce dimensionality and remove extremely sparse variables, diagnoses and health problems present in less than 1% of episodes were excluded. After this filtering step, the final analytical dataset contained 148 ICD-10-CM variables and 28 SNOMED CT variables.
6. Dataset Splitting: The final dataset of 4,369 episodes (2,758 non-complex and 1,611 complex) was split into training (70%, 3,058 episodes) and test (30%, 1,311 episodes) sets using stratified sampling.

### 2.3. Model Implementation

Four supervised learning algorithms were implemented in two variants (with and without SNOMED CT), resulting in eight total models: Random Forest (RF), Logistic Regression (LR), XGBoost and LinearSVC.

All models utilized 5-fold cross-validation combined with RandomizedSearchCV for hyperparameter optimization, guided by the ROC AUC metric.

To address the class imbalance inherent in the dataset (comprising 1,611 complex episodes versus 2,758 non-complex episodes) specific weighting strategies were applied during training: RF, LR and LinearSVC models were configured using the class_weight=‘balanced’ parameter to adjust weights inversely proportional to class frequencies; for XGBoost the scale_pos_weight hyperparameter was utilized to balance the positive (complex) class during the gradient boosting process.

For LR and LinearSVC, a StandardScaler was integrated into the pipeline to prevent data leakage, fitting only on the training folds.

An Out-Of-Fold (OOF) scheme was used in the train subset to find the decision threshold that maximizes the F1-score, ensuring the final classification was optimized rather than based on an arbitrary 0.5 value.

## 3. Results

### 3.1. Performance Metrics

The results across all models are shown in Table 1 and they indicated that the inclusion of SNOMED CT consistently but slightly improved predictive performance.

**Table 1:** Results.

| **Model Variant** | **Sensitivity** | **Specificity** | **F1-score** | **AUC (Confidence Interval 95%)** | **Threshold** |
|---|---|---|---|---|---|
| RF (ICD-10-CM only) | 0.7888 | 0.7621 | 0.7182 | 0.8503 (0.8293, 0.8713) | 0.4200 |
| RF (ICD-10-CM + SNOMED) | 0.8178 | 0.7681 | 0.7383 | 0.8666 (0.8472, 0.8861) | 0.4300 |
| LR (ICD-10-CM only) | 0.6957 | 0.8273 | 0.6985 | 0.8353 (0.8130, 0.8576) | 0.4900 |
| LR (ICD-10-CM + SNOMED) | 0.7930 | 0.7597 | 0.7192 | 0.8554 (0.8348, 0.8759) | 0.4000 |
| XGBoost (ICD-10-CM only) | 0.7826 | 0.7766 | 0.7228 | 0.8494 (0.8282, 0.8707) | 0.4100 |
| XGBoost (ICD-10-CM + SNOMED) | 0.7743 | 0.8188 | 0.7428 | 0.8647 (0.8450, 0.8843) | 0.4800 |
| LinearSVC (ICD-10-CM only) | 0.7081 | 0.8176 | 0.7008 | 0.8357 (0.8135, 0.8580) | -0.0530 |
| LinearSVC (ICD-10-CM + SNOMED) | 0.7702 | 0.7814 | 0.7181 | 0.8552 (0.8346, 0.8758) | -0.1033 |

### 3.2. Statistical Significance and Clinical Application

Besides a better AUC and F1 in all models enriched with SNOMED CT, the DeLong test confirmed that the differences in AUC between the ICD-10-CM only models and the hybrid models (ICD-10-CM plus SNOMED CT) were statistically significant (p < 0.05) in all cases, showing that adding SNOMED CT improved model prediction capacity. The statistical analysis is shown in Table 2.

**Table 2:** Statistical analysis.

| **Model** | **Number of evaluated episodes** | **AUC without SNOMED** | **AUC with SNOMED** | **AUC difference** | **DeLong p value** |
|---|---|---|---|---|---|
| RF | 1311 | 0.8503 | 0.8666 | 0.0163 | 7.74E-08 |
| LR | 1311 | 0.8353 | 0.8554 | 0.0200 | 1.83E-05 |
| XGBoost | 1311 | 0.8494 | 0.8647 | 0.0152 | 3.64E-04 |
| LinearSVC | 1311 | 0.8357 | 0.8552 | 0.0195 | 3.61E-05 |

The XGBoost model with SNOMED CT was selected as the most suitable for clinical application due to its superior F1-score (0.7428), which provides the best balance between resource efficiency (minimizing false positives) and patient safety (minimizing false negatives).

### 3.3. SHAP Interpretation

Figure 1 shows the SHAP (SHapley Additive exPlanations) analysis for the XGBoost model with SNOMED CT.

**Figure 1:**
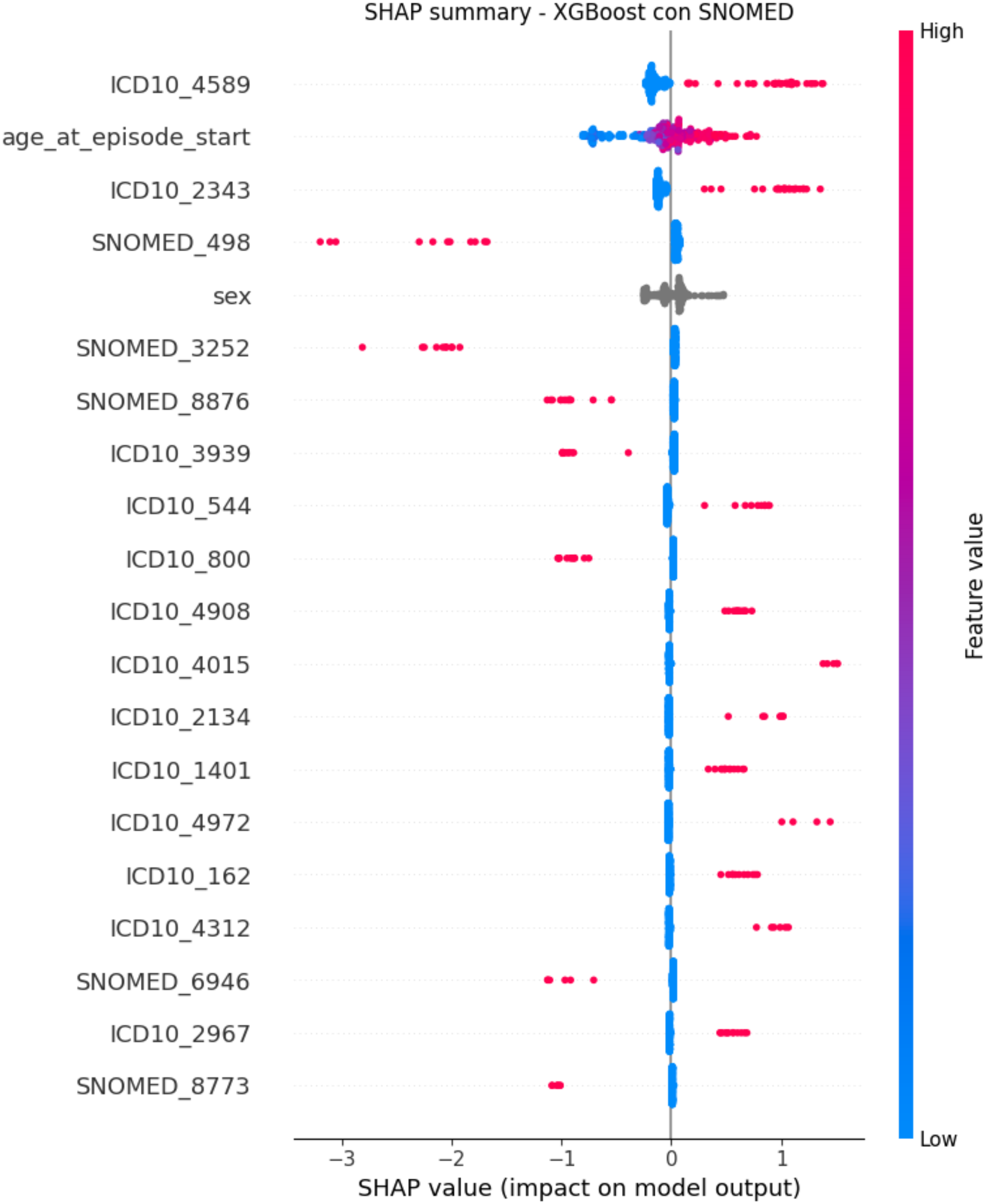
SHAP plot for XGBoost with SNOMED CT.

The SHAP analysis for the hybrid XGBoost model (with SNOMED CT) identifies the twenty most influential variables, revealing a clear distinction between risk and protective factors. Complexity factors primarily include ICD-10-CM codes for atherosclerotic heart disease (ICD10_4589), acute renal failure (ICD10_2343), acute respiratory failure (ICD10_544), paroxysmal atrial fibrillation (ICD10_4908), neoplasm-related pain (ICD10_4015), severe sepsis with septic shock (ICD10_2134), acute lower respiratory infection (ICD10_1401), unspecified falls (ICD10_4972), hypokalemia (ICD10_162) and heart failure (ICD10_2967). In contrast, all identified SNOMED CT concepts, specifically bladder tumor (SNOMED_498), benign prostatic hyperplasia (SNOMED_3252), gonarthrosis (SNOMED_8876), abdominal eventration (SNOMED_6946) and right knee osteoarthritis (SNOMED_8773) act as protective factors that decrease the probability of complexity, a trend also seen in ICD-10-CM codes for malignant prostate neoplasm (ICD10_3939) and post-term pregnancy (ICD10_800). Among demographic variables, while age at episode start is a significant risk factor, sex exhibits a notably weak and neutral impact on the model’s complexity predictions.

## 4. Discussion

### 4.1. Analysis of the Impact of SNOMED CT

The results demonstrate a consistent upward trend in AUC and F1 metrics when SNOMED CT is included, with improvements being statistically significant according to the DeLong test. However, the narrow margin of improvement raises the question of its clinical relevance.

As observed in the SHAP analysis, the most influential SNOMED CT concepts (e.g., bladder tumor, prostatic hyperplasia) were diagnostic entities rather than signs or symptoms. This suggests that the theoretical advantage of SNOMED CT (which is capturing early or subtle clinical manifestations) was not fully realized in this experiment. This emulation of ICD-10-CM behavior by SNOMED CT may occur because signs and symptoms are not systematically recorded or are overshadowed by established diagnoses.

Interestingly, all SNOMED CT concepts identified among the most influential features acted as protective factors. Rather than indicating a protective effect of these conditions themselves, this finding may reflect that these chronic, well-established diagnoses are more frequently recorded in clinically stable patients.

### 4.2. Comparative Analysis and Project Novelty

This study’s approach offers several distinctions from existing literature. Unlike Roberts et al. [1], who focused on a specific pathology (pneumonia), this work evaluates SNOMED CT’s capacity to characterize complexity across all types of hospital admissions. Furthermore, while Chrusciel et al. [4] performed an exclusionary comparison between structured and unstructured data and Chen [3] used SNOMED CT to predict discharge ICD-10 codes, this research focuses on the predictive superiority of a hybrid model (ICD-10-CM + SNOMED CT) against the ICD-10 standard.

The findings of this study align with the logic of the Queralt system, which suggests that combining different types of clinical data (diagnoses and procedures) significantly improves risk adjustment and cost prediction [7, 8]. In this regard, our results support the hypothesis that adding SNOMED CT to ICD-10-CM provides a similar synergy when predicting complex hospital admissions.

### 4.3. Data Quality and Documentation Workflows: Institutional Implications

Although recording health problems has improved significantly at the Hospital Clínic de Barcelona after adopting SNOMED CT as the standard terminology to code them and using for this purpose a NLP-based tool thanks to the work described by Asensio et al. [9], the latent potential of SNOMED CT remains partially eclipsed due to the current coding asymmetry in hospital admissions between ICD-10-CM and SNOMED CT: diagnostics in ICD-10-CM are professionally coded by documentalists while coding health problems in SNOMED CT is a task for physicians [9], who are not professional documentalists.

However, given that our results confirm a slight predictive superiority, it suggests that improving the completeness and standardization of SNOMED CT recording could increase its utility for predictive modelling and clinical decision support.

Anyhow, the lack of a massive improvement in the performance of the tested machine learning models points to a need for identifying gaps in recording quality rather than a limitation of the terminology itself.

An additional institutional consideration concerns the different documentation workflows underlying both terminologies. In our institution, SNOMED CT health problems are recorded longitudinally at the patient level by clinicians before, during and after hospital admissions as part of routine clinical care, whereas ICD-10-CM diagnoses, including those flagged as Present on Admission (POA), are assigned retrospectively at the episode level by professional clinical coders to fulfil administrative and legal requirements, with a minimum delay of approximately 30 days after discharge. Consequently, although the hybrid ICD-10-CM plus SNOMED CT model demonstrated superior predictive performance, its immediate translation into real-time clinical decision support is currently constrained by the delayed availability of ICD-10-CM POA information rather than by limitations of the predictive model itself. Therefore, future efforts should focus not only on improving the completeness and standardization of SNOMED CT documentation, but also on facilitating the earlier availability of structured admission diagnoses, thereby enabling the routine deployment of predictive models during the patient’s clinical pathway.

### 4.4. International Alignment and Reproducibility

Finally, following the vision of Lee et al. [2], this project utilizes international standards to ensure that these predictive tools are not isolated solutions.

### 4.5. Limitations

This study has several limitations that should be considered when interpreting the results. First, it was conducted using retrospective data from a single tertiary hospital, which may limit the generalizability of the findings to other healthcare settings with different patient populations or clinical coding practices.

Second, although only pre-admission medical history was considered to ensure a true prediction scenario, SNOMED CT coding at our institution is not yet systematic: unlike ICD-10-CM, which is professionally coded for administrative and research purposes, SNOMED CT recording depends on routine clinical documentation by physicians [9]. Consequently, the predictive contribution of SNOMED CT may currently be underestimated due to incomplete or heterogeneous registration rather than limitations of the terminology itself.

Third, the models were internally validated using a train-test split with cross-validation for hyperparameter optimization, but no external validation cohort was available. Future studies should assess the reproducibility of these findings in independent hospitals and healthcare systems where SNOMED CT adoption and coding quality may differ.

Fourth, although statistically significant improvements were observed after incorporating SNOMED CT, the absolute increase in predictive performance was modest. Therefore, the clinical relevance of this improvement should be interpreted in the context of its potential benefits for clinical decision support, patient safety and healthcare resource planning.

Finally, this study evaluated ICD-10-CM and SNOMED CT because they represent the coding systems currently used in routine clinical practice at our institution. ICD-11 was designed to provide greater clinical granularity and semantic expressiveness than ICD-10-CM, which may alter the degree of complementarity between diagnostic classifications and SNOMED CT. Since ICD-11 has not yet been implemented in our hospital, its potential impact could not be assessed. Future studies should therefore evaluate whether the transition to ICD-11 modifies the incremental predictive value currently observed when combining ICD-10-CM and SNOMED CT.

## 5. Conclusion

The study indicates that incorporating SNOMED CT medical history refines the prediction of complex hospital admissions. Specifically, SNOMED CT provides complementary information that improves predictive performance across all evaluated machine learning algorithms. The consistency of these improvements across four different algorithms suggests that SNOMED CT adds meaningful predictive value beyond that captured by ICD-10-CM alone, even if the absolute gain is modest.

However, the full potential of SNOMED CT is likely to emerge as documentation of health problems becomes increasingly systematic and complete. Clinical validation of these findings requires a standardized and rigorous approach to SNOMED CT documentation, comparable to the established standards of traditional ICD-10-CM coding.

Future multicenter studies should assess whether systematic SNOMED CT documentation further enhances predictive performance and supports the development of robust clinical decision support systems.

Beyond the predictive findings, this study also highlights the importance of documentation workflows in determining the practical implementation of clinical prediction models. While SNOMED CT and ICD-10-CM provide complementary information, maximizing their clinical utility will require both high-quality structured documentation and documentation processes that make relevant diagnostic information available early enough to support decision-making during hospital admission. Future research should also reassess these findings following the implementation of ICD-11, whose greater semantic granularity may further influence the relationship between diagnostic classifications and SNOMED CT.

## 6. Declarations

This study was approved by the corresponding Research Ethics Committee of the Hospital Clínic de Barcelona. Given its retrospective design and the use of pseudonymized routinely collected clinical data, the requirement for informed consent was waived by the Ethics Committee. This research received no specific grant from any funding agency in the public, commercial or not-for-profit sectors. The authors declare that they have no competing interests.

## 7. Data Availability

To facilitate reproducibility, the complete source code used for data preprocessing, model training, statistical analysis and generation of the study results has been made publicly available through a permanent Zenodo repository (DOI: 10.5281/zenodo.21255767) [10]. However, the datasets cannot be publicly shared due to institutional and ethical restrictions.

## 8. Acknowledgements

The authors gratefully acknowledge Eloy Martinez-Heras for his valuable comments and support during the development of this study.

## 9. Trial registration number

Clinical trial number: not applicable.

## References

1. Roberts, L., Lanes, S., Peatman, O. and Assheton, P. 2023. “The importance of SNOMED CT concept specificity in healthcare analytics.” Health Information Management Journal 53: 157 –165. 10.1177/18333583221144662

2. Lee, H., Kim, S., Moon, H., Lee, H., Kim, K., Jung, S. and Yoo, S. 2024. “Hospital Length of Stay Prediction for Planned Admissions Using Observational Medical Outcomes Partnership Common Data Model: Retrospective Study.” Journal of Medical Internet Research 26. 10.2196/59260

3. Chen, C. Use of machine learning and SNOMED CT encoded health problems to predict hospital discharge diagnoses [Bachelor’s thesis]. Barcelona: Universitat de Barcelona; 2025. Available from: https://diposit.ub.edu/items/3bb547ce-c8eb-4c18-8f18-34df3708b708

4. Chrusciel, J., Girardon, F., Roquette, L., Laplanche, D., Duclos, A. and Sanchez,S. 2021. “The prediction of hospital length of stay using unstructured data.” BMC Medical Informatics and Decision Making 21. 10.1186/s12911-021-01722-4

5. Chen, J., Wen, Y., Pokojovy, M., Tseng, T. L., McCaffrey, P., Vo, A., Walser, E. and Moen, S. 2024. “Multi-Modal Learning for Inpatient Length of Stay Prediction.” Computers in Biology and Medicine 171. 10.1016/j.compbiomed.2024.108121

6. Bacchi, S., Tan, Y., Oakden-Rayner, L., Jannes, J., Kleinig, T. and Koblar, S. 2022. “Machine Learning in the Prediction of Medical Inpatient Length of Stay.” Internal Medicine Journal 52. 10.1111/imj.14962

7. Monterde, D., Cainzos-Achirica, M., Cossio-Gil, Y., García-Eroles, L., Pérez-Sust, P., Arrufat, M., Calle, C., Comin-Colet, J. and Velasco, C. 2020. “Performance of Comprehensive Risk Adjustment for the Prediction of In-Hospital Events Using Administrative Healthcare Data: The Queralt Indices.” Risk Management and Healthcare Policy 13. 10.2147/RMHP.S228415

8. Folguera, J., Buj, E., Monterde, D., Carot-Sans, G., Cano, I., Piera-Jiménez, J. and Arrufat, M. 2024. “Retrospective analysis of hospitalization costs using two payment systems: the diagnosis related groups (DRG) and the Queralt system, a newly developed case-mix tool for hospitalized patients.” Health Economics Review 14. 10.1186/s13561-024-00522-6

9. Asensio Blasco, E., Borrat Frigola, X., Pastor Duran, X., Conesa González, A., Macià, N., Sánchez Barcenilla, D., Garrido Bejar, R. and Frid, S. 2025. “From Admission to Discharge: Leveraging NLP for Upstream Primary Coding with SNOMED CT.” Journal of Medical Systems 49:68. 10.1007/s10916-025-02200-4

10. David Sánchez Barcenilla. (2026). dasanbarc/predicting_hospital_admission_complexity_with_icd10_snomed: predicting_hospital_admission_complexity_with_icd10_snomed_v2 (Version v2). Zenodo. 10.5281/zenodo.21255767

